# Conflict Exposure and Delayed Contact Tracing During the Ebola Bundibugyo Virus Outbreak in the Democratic Republic of Congo: An Ecological and Repeated-Measures Analysis

**DOI:** 10.64898/2026.12.21.26371145

**Authors:** Jacques L. Tamuzi, Laetitia D. Luyindula

## Abstract

**Background:** Contact tracing is a cornerstone of Ebola Bundibugyo Virus (BDBV) control, but it depends on safe access to communities. Armed violence in eastern Democratic Republic of the Congo (DRC) has repeatedly been reported to hinder response activities. Quantitative evidence linking conflict intensity to the timeliness of contact follow-up remains limited. The objective of this study was therefore estimating the association between conflict events and fatalities and delayed BDBV contact tracing in highest conflict exposure, including Ituri, Nord-Kivu, and Tshopo.

**Methods:** We used province-level situation-report data from the 2026 BDBV outbreak in DRC (14 May–12 December 2026) with monthly counts of civilian-targeting conflict events and fatalities in Ituri, Nord-Kivu, and Tshopo provinces. The outcome, delay in contact tracing (Yes/No), was defined as fewer than 90% of listed contacts being seen on a reporting day (<90%). We estimated prevalences with cluster-bootstrap 95% confidence intervals (CIs), and odds ratios (OR) and prevalence ratios with cluster-robust 95% CIs using logistic, modified Poisson, province fixed-effects and contact-count binomial models, adjusting for cumulative cases and time.

**Results:** Contact tracing was delayed in 83.8% of records (95% CI 74.9–91.5). The prevalence of delay increased from 60.0% (95% CI 32.3–85.0) in province-months with no conflict events to 85.9% (69.8–96.3) with 1–19 events and 90.2% (82.5–97.4) with 20 or more events. Each 10 additional events was associated with higher odds of delay (crude OR 1.46 (95% CI 0.97–2.20); adjusted for cumulative cases and time, OR 1.39 (95% CI 0.80–2.42)); for fatalities the adjusted OR was 1.03 (95% CI 0.89–1.19). In the province fixed-effects model, which uses only within-province, month-to-month variation, the OR per 10 events was 1.60 (95% CI 1.03–2.49) and per 10 fatalities 1.13 (95% CI 1.02–1.26).

**Conclusions:** Delayed contact tracing was common in Ituri, Nord-Kivu and Tshopo and was more frequent in province-months with more conflict events. In conflict-affected parts of DRC, the most realistic way to keep Ebola contact tracing going is to place it in the hands of people communities already trust, such as volunteers, chiefs and displaced-camp leaders. Technology should back them up, not replace them, through phone follow-up where networks exist, drones to carry samples from remote sites, faster local testing, and offline digital tools that feed contacts into the national surveillance system.

## 1. Introduction

Ebola virus disease (EVD) is a severe, frequently fatal haemorrhagic illness that spreads through direct contact with the blood and body fluids of infected people or of the deceased. Because the incubation period can last up to 21 days and infectiousness rises with symptom severity, the rapid identification and daily follow-up of contacts remains a cornerstone of outbreak control alongside case isolation, safe and dignified burials, infection prevention and control, and, where available, ring vaccination [1–4]. In the West African epidemic of 2014–2016, the proportion of contacts traced and the speed with which new cases were among the key determinants of whether Ebola transmission could be brought below the reproduction threshold [8–10]. The 2018–2020 Ebola outbreak in North Kivu and Ituri provinces, took place in an area that has experienced armed conflict for decades, with dozens of armed groups, repeated attacks on civilians, mass displacement and a legacy of mistrust toward state institutions and humanitarian actors [1,5,6]. However, ring vaccination strategies in turn depend on contact lists with vaccine delivery to contacts and contacts of contacts was the design principle of the Ebola “Ça Suffit” trial [7] and and less record of armed conflict compared to the current scenario had a significant role in tracing contacts and contained the outbreak.

On 15 May 2026, an outbreak of Ebola disease caused by BDBV was reported in Ituri Province, the DRC’s 17th Ebola outbreak, and the World Health Organization (WHO) declared it a Public Health Emergency of International Concern [8]. No licensed vaccine or specific therapeutic exists for BDBV, and diagnostics and countermeasures were developed for Zaire ebolavirus [8–10]. Furthermore, the current insecurity could be worse than earlier Ebola outbreaks in Eastern DRC. In eastern DRC, insecurity is not a side issue for contact tracing, a recent armed attack in North Kivu left more than 1,000 contacts lost to follow-up [11], and WHO notes that ongoing conflict restricts the movement of surveillance teams and complicates tracing [12]. Modelling studies suggested that conflict exacerbated that epidemic [5], and a statistical analysis examined how violent events related to transmission [6]. Furthermore, insecurity affected the response by interrupting surveillance and contact follow-up, forcing temporary suspension of activities, limiting access to communities and fuelling suspicion toward the response [6,13,14]. Contact tracing is central to Ebola control because it finds new cases early and breaks transmission chains Insecurity could reduce the proportion of listed contacts who can be reached each day, creating a backlog of unseen contacts and delaying case finding. Early modelling suggested the outbreak was already much larger than ascertained when it was declared [15], and a field investigation in Ituri highlighted the challenge of responding in an active humanitarian and security crisis [9].

There is little direct, quantitative evidence on one specific operational link in the current BDBV causal chain, the intensity of armed conflict, and contact tracing. Documenting whether conflict intensity predicts the indicator, and how large any effect is once the size of the outbreak is considered, would help response planners decide where to pre-position security, community engagement and alternative follow-up approaches. In the Eastern DRC, the provinces with the most conflict are also those in which the outbreak is largest, and the contact-tracing workload is highest. A crude association between conflict and poor contact-tracing could therefore reflect an overstretched system rather than insecurity itself, or a mixture of both. Disentangling these explanations requires data with repeated measurements across provinces and time, and explicit adjustment for case burden. The aim of this study was therefore estimating the association between conflict events and fatalities and delayed contact tracing in largest outbreaks and the highest conflict exposure using repeated conflict measures, including Ituri, Nord-Kivu, and Tshopo.

## 2. Methods

### 2.1. Study design and reporting

We conducted an ecological and repeated-measures (province-by-day) observational analysis of routinely collected BDBV surveillance data and conflict event data in Nord Kivu, Ituri, and Tshopo from May 2026-December 2026.

### 2.2. Data sources and management

We used the Ebola tracker database, a compilation of national, province- and health-zone-level situation-report records covering 14 May to 12 December 2026. The file contained 11,809 records (208 national, 1,194 province-level and 10,407 zone-level records). Variables used were date, province, cumulative BDBV confirmed cases, cumulative deaths, contacts to follow (contacts listed for follow-up on the reporting day), contacts tracing seen and the percentage of listed tracing contacts seen. Tracing contact follow-up indicators were reported at province level. The analysis was therefore carried out at province level and as specified by the study team, restricted to three provinces: Ituri, Nord-Kivu, and Tshopo.

Conflict exposure was taken from the monthly humanitarian response plan of civilian-targeting events and fatalities for the DRC, which is derived from armed conflict location and event data (ACLED) and reports counts by province, month and year for 2026 (2,256 Admin 2-month rows; 1,028 events and 2,289 fatalities in total). the monthly humanitarian response plan was therefore used as the conflict source, and the merge was performed at the monthly rather than weekly level.

The BDBV province-level records were then merged with the conflict file by province, year and month records were eligible if they were province-level records from Ituri, Nord-Kivu or Tshopo, reported a positive number of contacts to follow, and reported the percentage of contacts seen. We cross-checked the reported percentage against tracing contacts seen divided by tracing contacts to follow; the maximum absolute discrepancy was 0.50% points, attributable to rounding. A previous-month (lag 1) conflict measure was added for sensitivity analysis. The cleaned dataset and codebook are provided as supplementary files.

### 2.3. Outcome

Delay in BDBV contact tracing was derived from the relationship between the contacts listed for follow-up and the percentage of those contacts seen. For each province-day record, the share of listed contacts seen was taken from the percentage of contacts seen, which equals contacts seen/contacts to follow × 100. Contact tracing was classified as delayed (Yes = 1) when fewer than 90% of listed contacts were seen, and as not delayed (No = 0) otherwise. The 90% cut-off was chosen as the primary definition because follow-up of at least 90% of listed contacts is a frequently used operational benchmark in Ebola response; as the cut-off is a pragmatic convention rather than a validated threshold, we examined cut-offs of 80% and 95% in sensitivity analyses. The number of contacts not seen computed as contract to follow minus contact seen was also used as a contact-level outcome in a binomial model.

### 2.4. Exposure and covariates

The primary exposures were the number of conflict events and the number of conflict-related fatalities recorded in the province in the calendar month of the situation report, scaled per 10 events and per 10 fatalities. Events were also categorized as none (0), low (1–19) and high (20 or more), and fatalities as none (0), low (1–29) and high (30 or more); cut-points were chosen to give approximately balanced groups of province-months with and without substantial violence. Variable definitions are summarized in **Table 1**. Adjusted models included the cumulative number of BDBV confirmed cases, entered as log10 to reflect its skewed distribution, and time since the first situation report (in 30-day units) to account for learning, scale-up of the response and secular changes in reporting. Because the number of contacts to follow is highly correlated with cumulative BDBV cases (Spearman rho 0.86), contacts to follow was used in place of cases in a sensitivity analysis rather than in the same model. Events and fatalities were highly correlated (rho 0.84) and were therefore modelled separately.

**Table 1.** Variables used in the analysis.

| **Variable** | **Definition** | **Source** |
|---|---|---|
| Delay in contact tracing (outcome) | Yes (1) if percentage of contacts seen<90%; No (0) otherwise; percenatage of contacts seen = contacts seen / contacts to follow × 100 | Ebola tracker, province-level situation reports |
| Conflict events | Civilian-targeting events in the province-month (sum of Admin 2 units); per 10 events or categories 0, 1–19, ≥20 | ACLED-based HRP monthly file |
| Conflict fatalities | Fatalities from those events in the province-month; per 10 fatalities or categories 0, 1–29, ≥30 | ACLED-based HRP monthly file |
| Cumulative cases | Cumulative confirmed cases in the province on the report date; log10-transformed | Ebola tracker |
| Contacts to follow | Contacts listed for follow-up on the report date; log10-transformed in sensitivity analysis | Ebola tracker |
| Time | Days since 14 May 2026 divided by 30 | Derived |
| Cluster | Province-month (22 clusters) | Derived |

*HRP = humanitarian response plan; ACLED = Armed Conflict Location and Event Data Project.*

### 2.5. Statistical analysis

We described the characteristics of records with and without delay using medians and interquartile ranges and compared them with Mann–Whitney tests. Prevalences of delay are reported with 95% CIs obtained by a cluster bootstrap (2,000 resamples of province-months within each stratum) [16], which respects the fact that conflict exposure is constant within a province-month and that records within a province-month are correlated. At the province-month level we computed Spearman correlations between conflict measures and the mean percentage of contacts seen, with 95% CIs obtained by the Fisher transformation using the Fieller–Hartley–Pearson standard error [17].

We hypothesized that higher conflict intensity would be associated with higher odds of delayed contact tracing. The association between conflict and BDBV contact tracing delay was estimated with logistic regression, reporting odds ratios (OR) with 95% CIs based on standard errors clustered on province-month [18,19]. Because BDBV contact tracing delay was common (more than 10% of records), odds ratios overstate prevalence ratios; we therefore also fitted modified Poisson regression with robust variance to estimate prevalence ratios (PR) [20]. Models were fitted crude and adjusted for log10 cumulative cases and time. We then carried out the following additional analyses, including a categorical-exposure model with a test for trend across categories, logistic model with province fixed effects, previous-month (lag 1) exposure, alternative outcome thresholds of 80% and 95%,adjustment for contact load instead of cases, binomial model for the number of contacts unseen out of contacts to follow, with robust variance, linear model for the percentage of contacts seen, giving the mean change in percentage points per 10 events; and sensitivity analysis of leave-one-province-out. Model discrimination was summarized with the area under the receiver operating characteristic curve (AUC), and multicollinearity with variance inflation factors.

All tests were two-sided, with a 5% significance level and no adjustment for multiplicity, and 95%CI.

### 2.6. Ethics

The analysis used publicly available, aggregated BDBV surveillance ((https://ebola-tracker.org/en/database) and conflict-event data (https://data.humdata.org/en/dataset/democratic-republic-of-congo-acled-conflict-data/resource/) without individual-level information. Formal ethical review was therefore not required.

## 3. Results

After restricting to province-level situation-report records with BDBV contact follow-up data from Ituri, Nord-Kivu and Tshopo, 458 province-day records were available for analysis between 2026-05-29 and 2026-12-12, covering 22 province-months. Ituri and Nord-Kivu contributed 164 and 169 records over 8 months each, and Tshopo 125 records over 6 months. Overall, BDBV contact tracing was classified as delayed in 384 of 458 records, a prevalence of 83.8% (95% CI 74.9–91.5); 74 records (16.2%) were classified as not delayed. Using the alternative cut-offs, the prevalence of BDBV contact tracing delay was 39.7% (<80% seen) and 94.8% (<95% seen); at the 95% threshold all records from Ituri and Nord-Kivu were classified as delayed.

**Table 2** shows that BDBV contact tracing delay was common in all three provinces. Nord-Kivu had the highest prevalence (94.7% of records delayed), followed by Ituri (79.9%) and Tshopo (74.4%). Nord-Kivu and Ituri also carried by far the largest workloads, with mean daily contact lists above 10,000 persons, compared with about 630 in Tshopo, and the highest conflict exposure (about 26 and 23 events per month on average). Tshopo recorded very few conflict events (mean 0.6 per month, maximum 2), yet three of every four of its records were delayed, indicating that delay in contact tracing was by no means confined to conflict-affected areas. Mean performance against the 90% target was similar in the three provinces (78.8%, 81.9% and 81.8% of contacts seen), so the higher prevalence of delay in Nord-Kivu reflects a consistently narrow miss of the target rather than a much lower mean. **Figure 1** shows the time course in each province.

**Figure 1:**
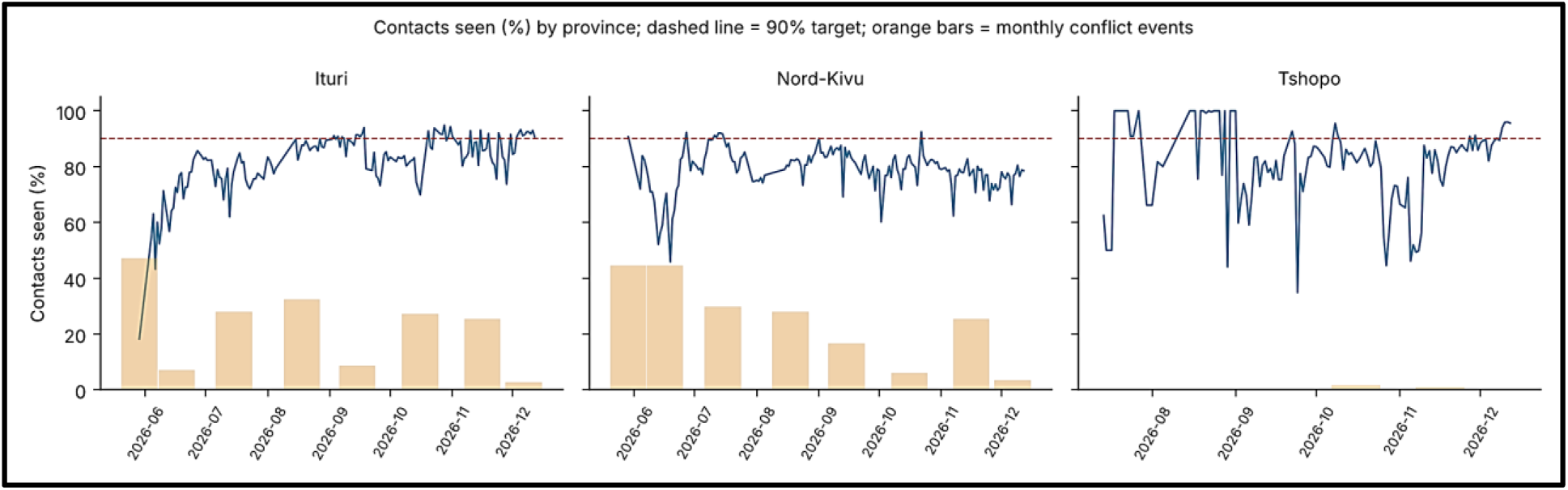
Daily percentage of listed contacts seen by province (blue line), the 90% target (red dashed line) and the monthly number of conflict events in the province (orange bars; common scale across panels).

**Table 2.** BDBV Contact-tracing performance and conflict exposure by province, 29 May–12 December 2026.

| **Province** | **Months** | **Records** | **Cum. cases** | **Mean contacts to follow** | **Mean % seen** | **Mean events/month** | **Mean fatalities/month** | **Delay, % (95% CI)** |
|---|---|---|---|---|---|---|---|---|
| Ituri | 8 | 164 | 8,590 | 11,730 | 81.9 | 23.0 | 74.0 | 79.9 (63.1–93.8) |
| Nord-Kivu | 8 | 169 | 3,863 | 10,724 | 78.8 | 26.4 | 60.4 | 94.7 (89.0–98.5) |
| Tshopo | 6 | 125 | 121 | 628 | 81.8 | 0.7 | 0.2 | 74.4 (49.5–90.0) |

*Delay = <90% of listed contacts seen. CIs by province-month cluster bootstrap.*

### 3.1. Characteristics by delay status

Records with BDBV contact tracing delay occurred in months with more conflict events (median 19 vs 3) and fatalities (median 24 vs 14) and with far more contacts to follow (median 9,040 vs 2,323) than records without delay (**Table 3**). Median cumulative case counts differed in the same direction (1,251 vs 186) but with very wide dispersion (interquartile range 16–7,308 among records without delay) and no statistical difference (p=0.91); the timing of records was also similar (median 4.3 vs 4.2 months after the first situation report). Thus, in these three provinces conflict exposure and contact-tracing workload are correlated, but outbreak size alone does not separate delayed from non-delayed records.

**Table 3.** Characteristics of records with and without delay in BDBV contact tracing (median [IQR])

| **Characteristic** | **Delay: Yes (n=384)** | **Delay: No (n=74)** | **p (Mann–Whitney)** |
|---|---|---|---|
| Conflict events in province-month | 19.0 [4.0-32.0] | 3.0 [0.0-29.0] | <0.001 |
| Conflict fatalities in province-month | 24.0 [2.0-95.0] | 14.0 [0.0-94.0] | <0.001 |
| Cumulative confirmed cases | 1250.5 [109.0-3239.5] | 185.5 [15.5-7308.0] | 0.911 |
| Contacts to follow | 9040.0 [1263.2-14367.2] | 2322.5 [489.0-13198.5] | <0.001 |
| Contacts seen (%) | 80.2 [75.5-83.9] | 92.5 [91.1-99.5] | <0.001 |
| Time since outbreak start (30-day units) | 4.3 [2.5-5.8] | 4.2 [3.2-6.4] | 0.084 |

### 3.2. Prevalence of delay by conflict exposure

The prevalence of BDBV contact tracing delay rose steadily across categories of monthly conflict events (**Table 4**, **Figure 2**). It was 60.0% (95% CI 32.3–85.0) in province-months without recorded events, 85.9% (95% CI 69.8–96.3) with 1–19 events and 90.2% (95% CI 82.5–97.4) with 20 or more events. The gradient was similar for fatalities: 69.7% (95% CI 36.5–89.5) with no fatalities, 86.3% (95% CI 70.1–97.7) with 1–29 fatalities and 89.1% (95% CI 80.0–97.4) with 30 or more. The mean percentage of contacts seen was 84.2% without events, 80.0% with low and 80.2% with high event counts. The confidence intervals of adjacent categories overlap and are wide, reflecting the small number of independent province-months (4, 8 and 10 in the three event categories). It is important to note that the exposure categories are nearly nested within provinces: all 70 records with no recorded events, and 55 of the 125 Tshopo records with 1–2 events, came from Tshopo, whereas every record with 20 or more events came from Ituri or Nord-Kivu (**Table 5**). The categorical comparison therefore largely contrasts Tshopo with the two eastern provinces.

**Figure 2:**
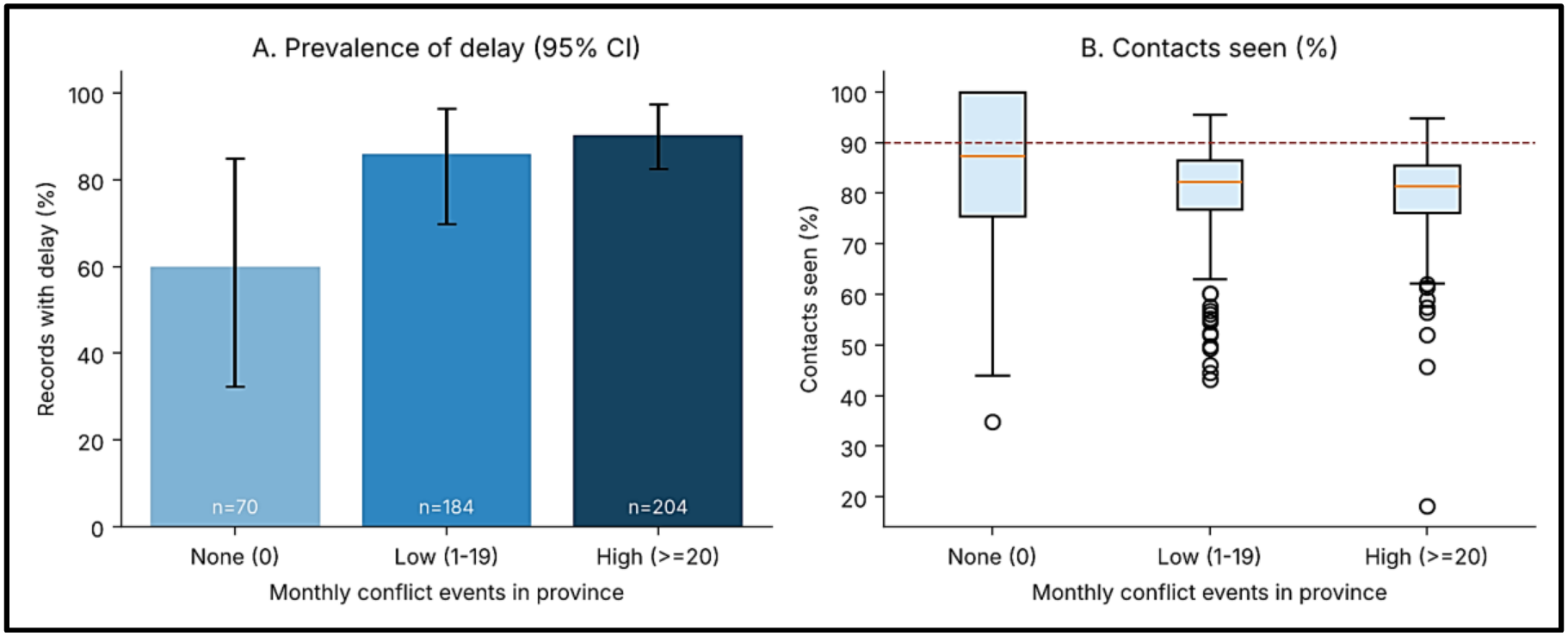
(A) Prevalence of delayed contact tracing (<90% of contacts seen) by monthly conflict events, with cluster-bootstrap 95% CIs. (B) Distribution of the percentage of contacts seen by category.

**Table 4.** Prevalence of delayed contact tracing by category of monthly conflict exposure.

| **Exposure category** | **Province-months** | **Records** | **Delayed records** | **Prevalence, % (95% CI)** |
|---|---|---|---|---|
| Events: None (0) | 4 | 70 | 42 | 60.0 (32.3–85.0) |
| Events: Low (1-19) | 8 | 184 | 158 | 85.9 (69.8–96.3) |
| Events: High (>=20) | 10 | 204 | 184 | 90.2 (82.5–97.4) |
| Fatalities: None (0) | 5 | 99 | 69 | 69.7 (36.5–89.5) |
| Fatalities: Low (1-29) | 8 | 175 | 151 | 86.3 (70.1–97.7) |
| Fatalities: High (>=30) | 9 | 184 | 164 | 89.1 (80.0–97.4) |

*95% CIs by province-month cluster bootstrap.*

**Table 5.** Monthly conflict exposure and BDBV contact-tracing performance by province-month.

| **Province** | **Month (2026)** | **Events** | **Fatalities** | **Records** | **Mean % seen** | **Delayed records, %** |
|---|---|---|---|---|---|---|
| Ituri | May | 54 | 247 | 1 | 18.2 | 100 |
| Ituri | Jun | 8 | 2 | 23 | 69.2 | 100 |
| Ituri | Jul | 32 | 95 | 28 | 77.1 | 100 |
| Ituri | Aug | 37 | 90 | 20 | 85.6 | 100 |
| Ituri | Sep | 10 | 14 | 27 | 86.6 | 63 |
| Ituri | Oct | 31 | 107 | 24 | 85.1 | 71 |
| Ituri | Nov | 29 | 147 | 29 | 85.6 | 79 |
| Ituri | Dec | 3 | 14 | 12 | 90.7 | 17 |
| Nord-Kivu | May | 51 | 103 | 1 | 90.7 | 0 |
| Nord-Kivu | Jun | 51 | 110 | 24 | 70.8 | 96 |
| Nord-Kivu | Jul | 34 | 94 | 28 | 84.1 | 82 |
| Nord-Kivu | Aug | 32 | 24 | 20 | 79.7 | 100 |
| Nord-Kivu | Sep | 19 | 26 | 27 | 82.6 | 96 |
| Nord-Kivu | Oct | 7 | 6 | 28 | 79.7 | 96 |
| Nord-Kivu | Nov | 29 | 111 | 29 | 75.9 | 100 |
| Nord-Kivu | Dec | 4 | 22 | 12 | 76.6 | 100 |
| Tshopo | Jul | 0 | 0 | 12 | 84.2 | 33 |
| Tshopo | Aug | 0 | 0 | 19 | 90.7 | 32 |
| Tshopo | Sep | 0 | 0 | 27 | 76.7 | 93 |
| Tshopo | Oct | 2 | 1 | 26 | 80.6 | 92 |
| Tshopo | Nov | 1 | 0 | 29 | 77.1 | 93 |
| Tshopo | Dec | 0 | 0 | 12 | 90.6 | 58 |

*Each row is one province-month (cluster) used in the analysis. May and December are partial months.*

At the province-month level, the mean percentage of BDBV contacts seen was not correlated with the number of conflict events (Spearman rho -0.19, 95% CI -0.59 to 0.28, n=22) or with fatalities (rho -0.19, 95% CI -0.59 to 0.27) **(Figure 3**). The interval is wide and compatible with anything from a moderate-to-strong negative to a weak-to-moderate positive correlation.

**Figure 3:**
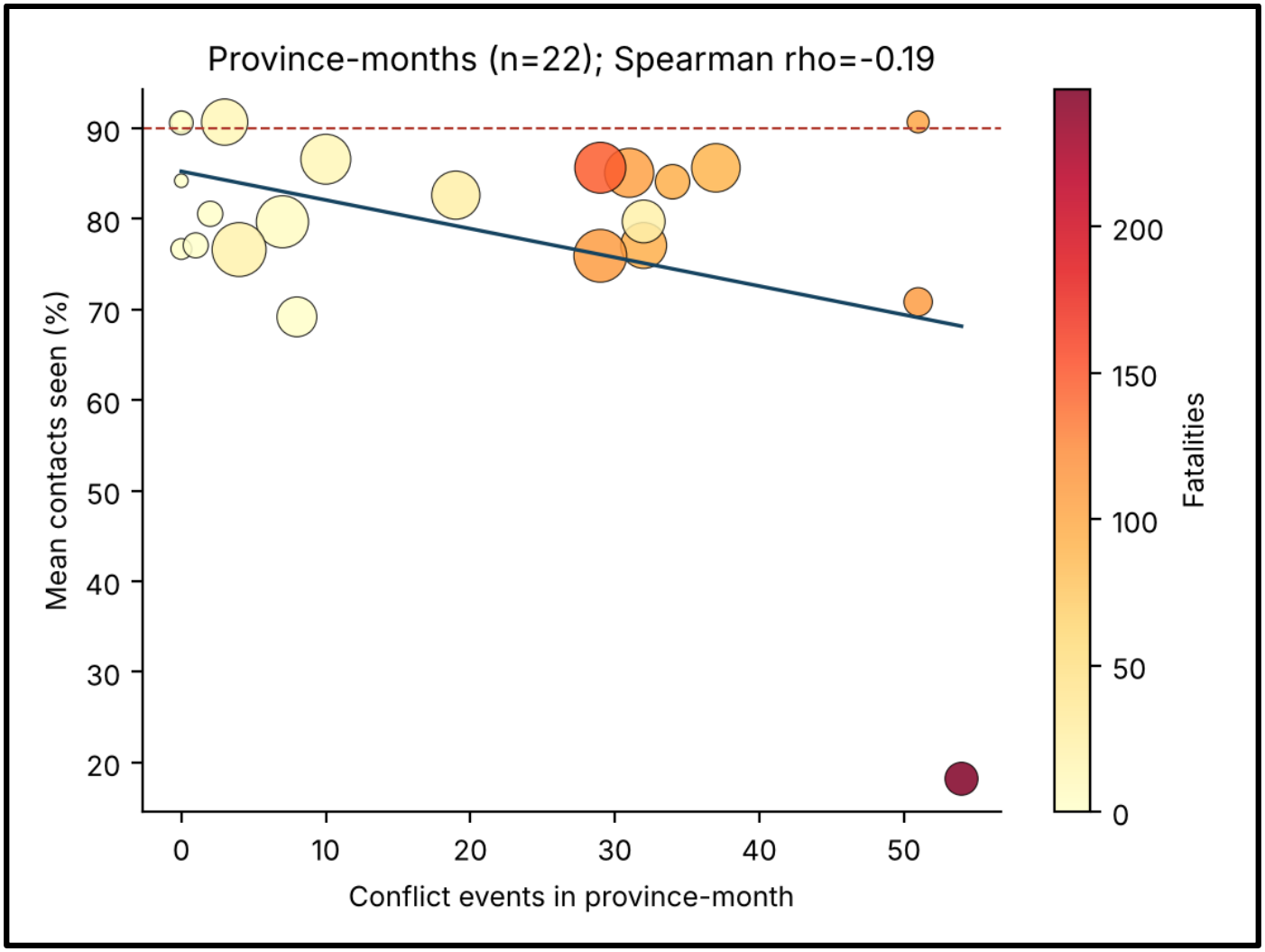
Mean percentage of contacts seen versus conflict events by province-month. Bubble size is proportional to the mean number of contacts to follow; colour shows conflict fatalities. The line is the ordinary least-squares fit; the dashed line is the 90% target.

### 3.3. Regression analyses

In unadjusted logistic regression, each additional 10 conflict events in the province-month were associated with higher odds of BDBV contact tracing delay (OR 1.46 (95% CI 0.97– 2.20); p=0.066) and the corresponding prevalence ratio was 1.06 (95% CI 0.99–1.12). Each additional 10 fatalities was not associated with BDBV contact tracing delay (OR 1.07 (95% CI 0.95–1.20); p=0.30). The crude model with events had an AUC of 0.67. After adjustment for cumulative cases and time, the point estimate for events changed little but became less precise (OR 1.39 (95% CI 0.80–2.42); p=0.24; PR 1.04 (95% CI 0.97–1.13)), and for fatalities it was close to 1 (OR 1.03 (95% CI 0.89–1.19); p=0.70; PR 1.00 (95% CI 0.99–1.02)). Neither cumulative cases (OR 1.10 per 10-fold increase; 95% CI 0.43–2.83; p=0.84) nor time (OR 0.95 per 30 days; 95% CI 0.64–1.43; p=0.82) was associated with delay in these three provinces. Discrimination was modest (AUC 0.65), and variance inflation factors were below 2 (events 1.66, cases 1.57, time 1.66), indicating that imprecision was not due to severe collinearity.

With categorical exposure and adjustment, the odds of BDBV contact tracing delay were higher for low (OR 9.9 (95% CI 1.6–60.7)) and for high conflict (OR 16.1 (95% CI 1.3– 193.6)) than for no conflict, and the trend across categories was borderline (OR per category 2.95; 95% CI 0.92–9.43; p=0.068).

In the province fixed-effects model, which relies only on month-to-month changes in conflict within provinces and removes all stable differences between provinces, the OR for events was 1.60 (95% CI 1.03–2.49) and for fatalities 1.13 (95% CI 1.02–1.26); these were the only continuous-exposure models whose 95% CIs excluded 1 (**Table 6**, **Figure 4**). The previous-month conflict measure was not associated with BDBV contact tracing delay (events OR 0.94 (95% CI 0.60–1.48); fatalities OR 0.95 (95% CI 0.83–1.09)). Using an 80% cut-off the adjusted OR was 1.01 (95% CI 0.63–1.63); at a 95% cut-off the model could not be estimated because Ituri and Nord-Kivu had no records at or above 95%. Adjusting for contact load instead of cases gave 1.17 (95% CI 0.67–2.05). In the binomial model for unseen contacts, the OR per 10 events was 1.01 (95% CI 0.89–1.16), and in the linear model the percentage of contacts seen changed by -0.4 percentage points (95% CI -2.8 to 2.0) per 10 events, an interval that includes both a 2.8-point decrease and a 2.0-point increase.

**Figure 4.**
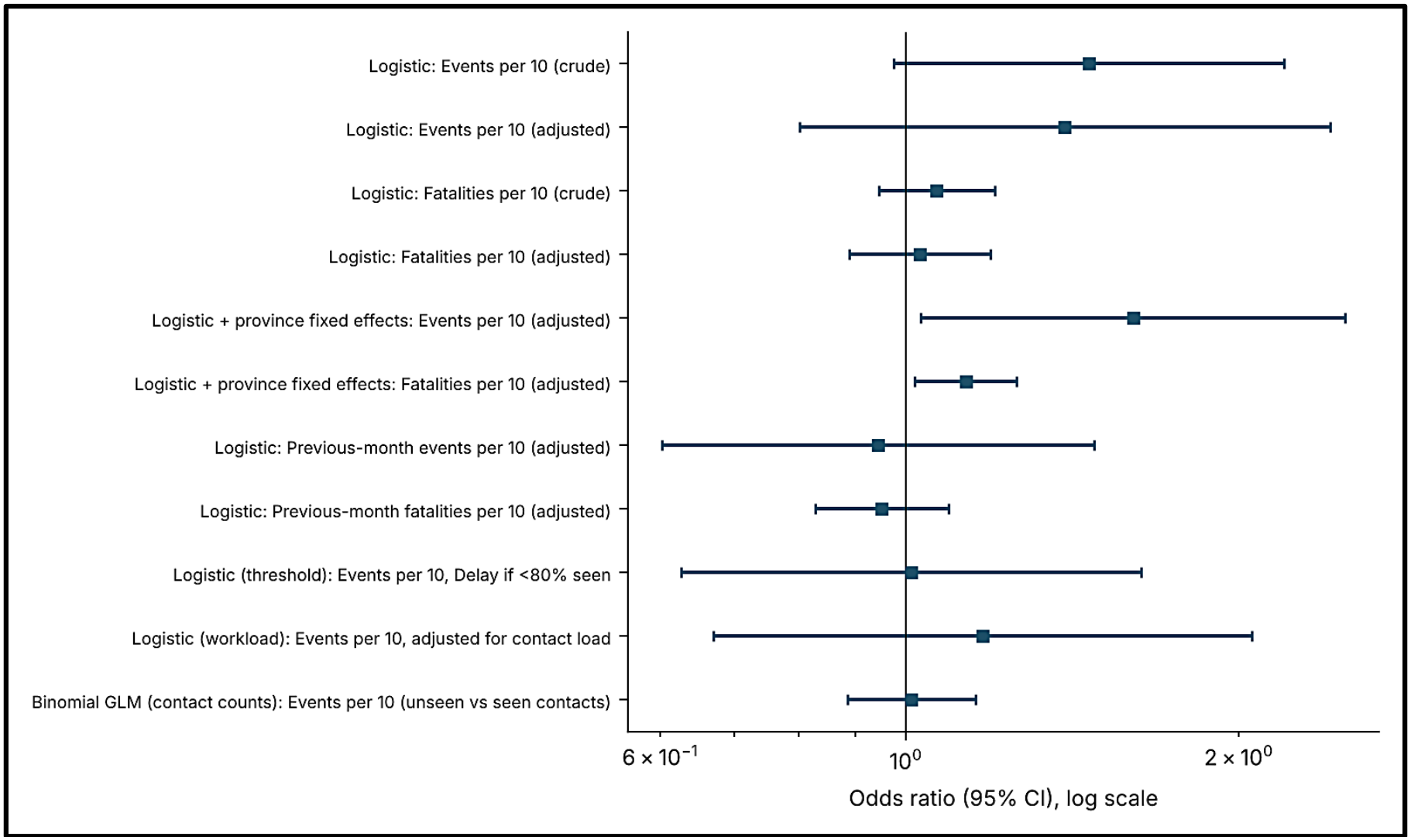
Odds ratios (95% CI) for the association between conflict exposure and delayed contact tracing across model specifications (log scale).

**Table 6.** Association between conflict exposure and delayed contact tracing: summary of models.

| **Exposure / analysis** | **Model** | **OR, PR or Δ** | **95% CI** | **p-value** |
|---|---|---|---|---|
| Events per 10, crude | Logistic | 1.46 | 0.97–2.20 | 0.066 |
| Events per 10, adjusted* | Logistic | 1.39 | 0.80–2.42 | 0.24 |
| Fatalities per 10, crude | Logistic | 1.07 | 0.95–1.20 | 0.30 |
| Fatalities per 10, adjusted* | Logistic | 1.03 | 0.89–1.19 | 0.70 |
| Events per 10, adjusted* (PR) | Modified Poisson (PR) | 1.04 | 0.97–1.13 | 0.26 |
| Fatalities per 10, adjusted* (PR) | Modified Poisson (PR) | 1.00 | 0.99–1.02 | 0.66 |
| Events per 10, province fixed effects | Logistic + province fixed effects | 1.60 | 1.03–2.49 | **0.036** |
| Fatalities per 10, province fixed effects | Logistic + province fixed effects | 1.13 | 1.02–1.26 | **0.022** |
| Previous-month events per 10 | Logistic | 0.94 | 0.60–1.48 | 0.80 |
| Previous-month fatalities per 10 | Logistic | 0.95 | 0.83–1.09 | 0.48 |
| Events per 10, delay if <80% seen | Logistic (threshold) | 1.01 | 0.63–1.63 | 0.96 |
| Events per 10, delay if <95% seen | Logistic (threshold) | NE | NE | NE |
| Events per 10, adjusted for contact load | Logistic (workload) | 1.17 | 0.67–2.05 | 0.58 |
| Events per 10, unseen vs seen contacts | Binomial GLM (contact counts) | 1.01 | 0.89–1.16 | 0.87 |
| Change in % contacts seen per 10 events (pp) | Linear | -0.39 | -2.77–1.99 | 0.75 |
| Change in % contacts seen per 10 fatalities (pp) | Linear | -0.12 | -0.71–0.48 | 0.70 |

Note: OR = odds ratio; PR = prevalence ratio; Δ = difference in percentage points (pp) of contacts seen. \*Adjusted for log10 cumulative cases and time since 14 May 2026. SEs are clustered on province-month. NE = not estimable

In leave-one-province-out analyses, which leave only two provinces in each fit, the adjusted OR for 10 additional events ranged from 1.23 (excluding Tshopo) to 1.71 (excluding Nord-Kivu), and all 95% CIs included 1 (**Figure 5**). The point estimates stayed above 1 whichever province was removed, but no single-province exclusion yielded a precise estimate.

**Figure 5.**
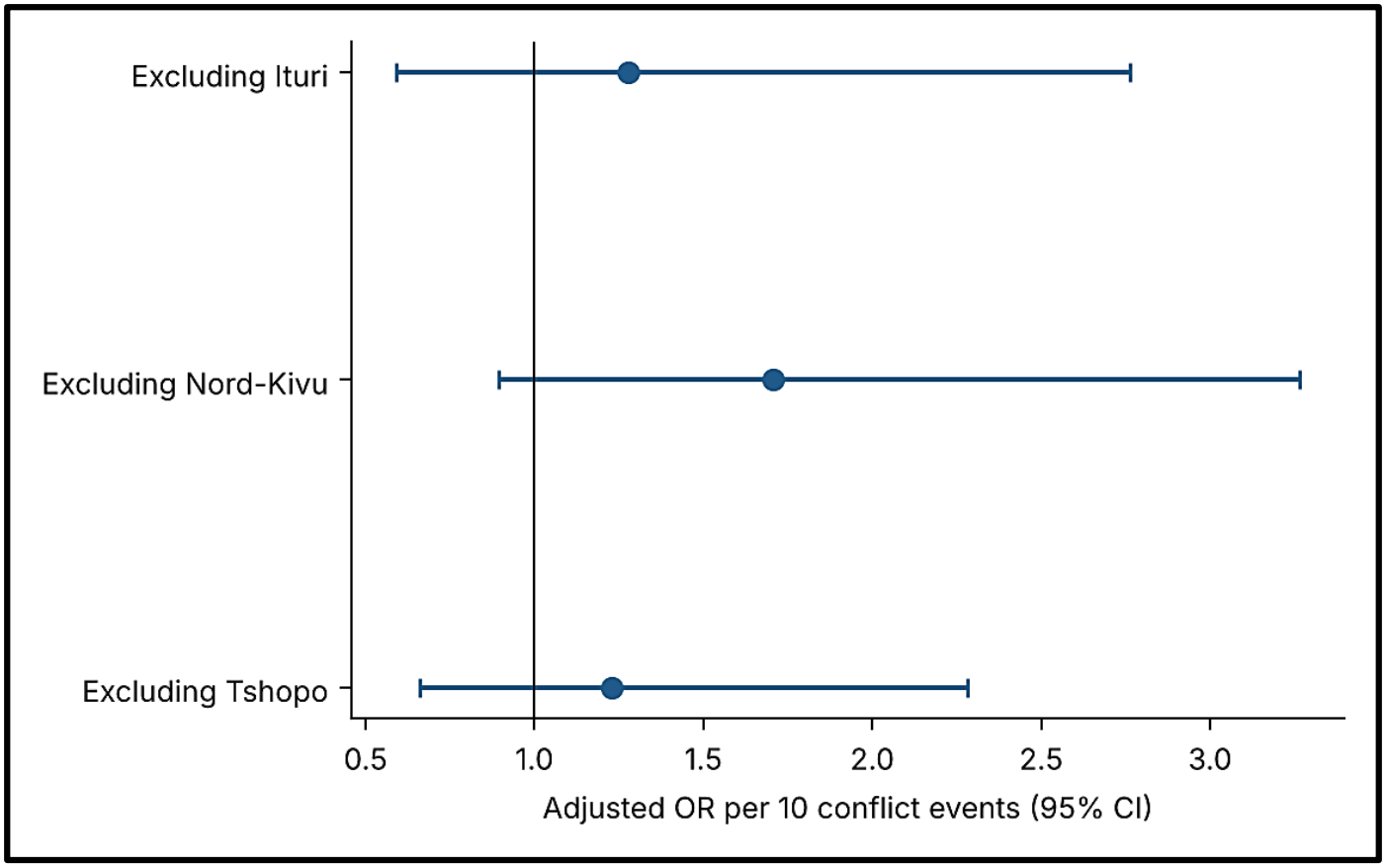
Leave-one-province-out analysis: adjusted odds ratio (95% CI) of delay per 10 additional conflict events.

## 4. Discussion

This study aimed to assess contact tracing delays during the 2026 Ebola virus disease (EVD) outbreak in three provinces of the DRC, including Ituri, Nord-Kivu, and Tshopo provinces. A delay was defined as fewer than 90% of listed contacts being seen. Delays in contact tracing were more common when there was more conflict. They affected 60% of records in province-months with no recorded conflict events, 86% in those with 1–19 events and 90% in those with 20 or more. Every 10 additional events went along with roughly 40–60% higher odds of delay (crude OR 1.46, adjusted OR 1.39, within-province OR 1.60). The pattern was weaker for fatalities, and it did not appear when we looked at conflict in the previous month or used a stricter threshold for delay. Our results were in the line with studies that intense conflict may be linked to delayed contact tracing [5,6]. Wells and colleagues showed that violent events were associated with delays in case isolation and with a higher estimated effective reproduction number, and projected that continued insecurity would substantially lengthen outbreak duration [5]. Wannier and colleagues similarly estimated that violent events increased transmission in affected health zones [6]. Population-level surveys in North Kivu documented low institutional trust and widespread misinformation, which may reduce the willingness of contacts to be listed and to accept daily visits [14]. More broadly, conflict is known to disrupt health systems, displace populations and increase the burden of epidemic-prone diseases [21]. Those studies, however, used geolocated events at fine spatial and temporal resolution and outcomes closer to the mechanism of interest. We used monthly counts at province level, which makes it difficult to detect effects that operate on the scale of days and health zones. A security incident in a health area can suspend contact follow-up for several days, but this is diluted in a measure that treats an entire province as exposed for an entire month. Such non-differential misclassification of exposure would generally bias estimates toward the null, so our estimates may understate any true effect.

In these three provinces, the part played by outbreak size and workload is less clear than the West African experience might suggest. There, rising case counts repeatedly overwhelmed contact tracing systems, and the proportion of contacts followed fell as each tracer’s workload grew [2,3,22]. In our data, neither cumulative cases nor time was clearly associated with delay once conflict was included in the model. Even so, the two provinces with the heaviest workloads, Ituri and Nord-Kivu, each had mean contact lists of more than 10,000 and missed the 90% target in most records (79.9% and 94.7%, respectively). Tshopo’s contact list was only about one-twentieth of that size, yet it also missed the target in three out of four records (74.4%). This suggests that the 90% benchmark was hard to reach in all three provinces. Factors besides workload and conflict may have mattered, including the number and training of tracers, transport, community acceptance and reporting practices [22,23]. Conflict may also affect workload and capacity at the same time. Displacement can increase the number of contacts to be traced, while restrictions on movement and security-related suspension of activities can reduce teams’ ability to reach them. Part of the delay attributed to case burden may therefore lie on the pathway from conflict to delay. In causal terms, case burden may be a confounder, a mediator or both [24], so we interpret the crude and adjusted estimates as a likely range for the total association. The high prevalence of delay in Tshopo, where there was very little conflict, shows that insecurity is not the only cause. Provinces reached later by the outbreak may have had less experienced teams, fewer trained tracers, logistical constraints, poor road networks or limited community engagement. All of these are recognised influences on contact tracing performance [22,23]. The fixed-effects using within-province model revealed higher estimates than the pooled analyses, with odds ratios of 1.60 for conflict events and 1.13 for fatalities. When we used conflict from the previous month instead, both estimates were close to 1. If heightened violence disrupted contact tracing straight away, we would expect to see a positive association within provinces in the same month. The fixed-effects model is also useful because it removes all differences between provinces that stay constant over time.

This study has several practical implications and recommendations. First, contact tracing fell short of the 90% target in most records in all three provinces, including the one with almost no conflict. The main way to improve performance appears to be building capacity that matches the case burden. This means recruiting and training more tracers and providing supervision, transport and data systems that can expand as the number of contacts grows. Second, in high-conflict provinces such as Ituri and Nord-Kivu, heavy workloads and insecurity occur together. Any further disruption would therefore affect a system that is already close to its limits. Although we could not precisely estimate the independent effect of insecurity, contingency planning for security incidents is still justified. Options include telephone follow-up where there is network coverage, recruiting tracers from local communities and allowing flexible follow-up windows. Third, building community trust is likely to help with both listing and following up contacts, whatever the security situation. Previous studies have identified trust as central to community acceptance of the response [13,14]. Investing in surge capacity and stronger health systems before outbreaks occur is also likely to pay off in settings like these [25]. Finally, routine surveillance reports should record, for each province or health zone, how many contacts were not seen and why (for example, inaccessibility, refusal, absence or another reason). This would help future studies examine how conflict leads to delay, instead of relying only on the overall follow-up indicator. Where teams cannot safely conduct door to door contact tracing, remote follow-up by phone call or SMS can keep contact monitoring going for people who have network coverage. Community-led tracing is probably the most realistic option in the most insecure areas, with trusted local volunteers, chiefs, and displaced-camp leaders listing contacts, checking on them daily and passing alerts to the response teams. The WHO reported that after more than 2,800 community leaders were engaged across Ituri, North Kivu, and South Kivu, people took part more readily in contact tracing, sample collection and safe burials [26]. This matters because many cases are only confirmed after death in the community, which reflects both gaps in early detection and people’s hesitation to seek care [27]. During the 2018 to 2020 North Kivu outbreak, voluntary community-based isolation of contacts interrupted transmission from the first generation of isolated contacts, and it could be revisited for contacts who cannot be followed safely, as long as it is supported and not coercive [28]. Technology can back up all of this, starting with drones, which “VillageReach” method has used in Equateur to carry lab samples from hard-to-reach facilities, with deployment possible within 72 hours and no infrastructure investment [29]; Ituri and North Kivu would need the same approach adapted to armed-group risk and airspace permissions. Decentralized molecular testing in Bunia and Mongbwalu has already raised daily testing capacity from 30 to 80 tests, which shortens the wait between symptoms, confirmation, and contact listing [30]. The official digital surveillance platform now brings case, contact, laboratory, and community data into one real-time view [31], and adding offline-capable mobile data collection would let community workers record contacts without a constant connection. Finally, mobile-phone data has been used to flag at-risk areas such as Kisangani [32], and combined with drone mapping of inaccessible areas it could help target scarce tracing resources, provided clear privacy safeguards are in place.

The strengths of this study include the use of routinely reported, repeated measurements across more than six months; an explicit, reproducible outcome definition with sensitivity analyses; clustered inference, in which prevalences were estimated using a cluster bootstrap rather than assuming independent daily records; triangulation across several model types, including a within-province analysis. This study has several limitations. First, it is ecological. Because conflict was measured for each province and month, we could not detect effects that occur within health zones or over a few days. Second, we used monthly conflict data because the weekly ACLED file was not available, which further reduced the level of detail over time. Third, our conflict measure included only events targeting civilians, as recorded in the HRP-ACLED file. It left out other events that may also affect access, such as battles between armed groups, and may have missed some events in remote areas. Fourth, our outcome relied on the reported overall percentage of contacts seen. This depends on how contact lists are compiled and updated and on the quality of reporting, and definitions may differ between provinces and over time. The 90% cut-off is also a convention. We could not estimate the model using a 95% cut-off because nearly all records were classified as delayed. Fifth, we had no information on why contacts were not seen and no contact tracing data for individuals or health zones. We therefore could not directly examine how conflict might lead to delay. Sixth, unmeasured confounding is likely. Road access, the number of trained tracers, community resistance and reporting practices are all likely to be related to both conflict and delay. Finally, we tested several model specifications, none of which had been set out in advance in a registered protocol. We also did not adjust the p-values for multiple comparisons.

Future work should use geolocated, weekly ACLED events linked to health-zone-level contact-tracing data, with time-to-event outcomes such as the time from case detection to completion of the contact list, and the proportion of contacts lost to follow-up. Distributed-lag models or case-crossover designs that compare a health zone with itself in weeks with and without violent events would address confounding by stable differences between locations and by outbreak size, while explicit mediation analysis could separate the effect of conflict through workload from effects through access. Collecting the reason for non-follow-up would allow direct quantification of the proportion of missed contacts attributable to insecurity. Qualitative research with contact tracers can provide context for how security incidents translate into interruptions.

## 5. Conclusion

Delayed BDBV contact tracing was very common in Ituri, Nord-Kivu and Tshopo during the 2026 EVD outbreak. It was also more frequent in province-months with more conflict events and fatalities. Adjusted and within-province analyses all gave statistically significant estimates. Our findings suggest that conflict may hinder BDBV contact tracing. The response should prioritise stronger contact tracing capacity and contingency plans for periods of insecurity. In conflict-affected parts of DRC, the most realistic way to keep Ebola contact tracing going is to place it in the hands of people communities already trust, such as volunteers, chiefs and displaced-camp leaders. Technology should back them up, not replace them, through phone follow-up where networks exist, drones to carry samples from remote sites, faster local testing, and offline digital tools that feed contacts into the national surveillance system. Both the response and future evaluations would also benefit from more detailed data on conflict and contact follow-up, including why contacts were missed.

## Data Availability

The analysis used publicly available, aggregated BDBV surveillance ((https://ebola-tracker.org/en/database) and conflict-event data (https://data.humdata.org/en/dataset/democratic-republic-of-congo-acled-conflict-data/resource/) without individual-level information.

## 6. Declarations

### Author Contributions

Conception : Jacques L Tamuzi.

Data collection : Jacques L Tamuzi.

Data curation: Jacques L Tamuzi and Laetitia D Luyindula.

Data analysis: Jacques L Tamuzi.

Writing first draft: Jacques L Tamuzi and Laetitia D Luyindula. Editing and reviewing: Jacques L Tamuzi and Laetitia D Luyindula.

### Data availability

All data are available from Ebola-tracker data portal (https://ebola-tracker.org/en/database) and

### Ethical approval

Not applicable; the study used publicly available aggregated data. Aggregated surveillance counts without personal identifiers were analysed.

### Use of AI assistance

Analysis code was firstly conceived by the authors and an AI system (Claude, Anthropic) assisted to correct errors.

